# How credible is the evidence that Basic Income would improve health? A structured expert elicitation linking microsimulation, value of information analysis and lived experience

**DOI:** 10.64898/2026.12.19.26370964

**Authors:** Anna Thew, Howard Reed, Jason Madan, Aase Villadsen, Hareth Al-Janabi, Julia Hines, Matthew Smith, Peter McMeekin, Andrew Suggitt, Sarah Stewart-Brown, Daniel Nettle, Kate E. Pickett, Elliott Johnson, Matthew Johnson

## Abstract

Governments at every income level face a dilemma when considering income policies as public health measures: observational evidence links low income to poor health and to health inequalities, but causality is contested, cash transfer trials have produced mixed results, and trials may be slow, costly or infeasible. We assessed whether evidence that a Basic Income would improve health in the United Kingdom is strong enough to act on, using structured expert elicitation, a formal method for documenting expert judgement not previously applied to income policy. A panel of 13 experts from ten fields, including epidemiology, health economics, psychiatry and community engagement, met four times between June 2025 and November 2026. Before each discussion, members recorded individual judgements, rationales and potential biases, and their recommendations were tested in microsimulation, value of information analysis and a lived experience panel. Judgements of the accuracy of existing estimates were evenly spread, with no member choosing either extreme: arguments for underestimation centred on omitted benefits of secure, predictable income, and arguments for overestimation on confounding, reverse causality and using differences between people to predict the effect of changing a person’s income. Panel-recommended revisions left the main estimates robust. In a final assessment, ten of 11 respondents judged that the evidence had improved to a moderate or large extent, becoming more precise, robust and transparent rather than more favourable to Basic Income; six favoured a pilot or trial and two that no further evidence was needed. The panel broadly accepted that income affects health but disagreed about how much, for reasons traceable to specific modelling choices. Structured elicitation offers governments, including in low- and middle-income countries where trials are often unaffordable, a transparent and transferable way to judge whether evidence on upstream policies is strong enough to act on.

## Introduction

Evidence that low income and income inequality are associated with poor health is extensive. Systematic and scoping reviews of cash transfer interventions resembling Basic Income report mixed but generally positive effects, with the strongest effects on birthweight and mental health [1]. Panel analysis of the UK Household Longitudinal Study (UKHLS, also known as Understanding Society) shows a strong inverse relationship between income and the likelihood of clinically significant mental and physical health problems, with a flatter gradient at higher incomes [2]. Applying those coefficients in microsimulation, we estimated that, depending on their generosity, Basic Income schemes could prevent or postpone between 124,000 and 1.005 million cases of anxiety and depression and between 118,000 and 1.042 million cases of physical health problems among UK adults each year [3].

The question has global reach. Cash transfers are among the most widely used social protection instruments in low- and middle-income countries, where a Cochrane review found that unconditional transfers could improve some health outcomes, such as the likelihood of illness and food security, while their effects on depression remain uncertain [4]. Experimental evidence from Kenya suggests that unconditional transfers can improve psychological wellbeing [5], and the Commission on Social Determinants of Health identified income and social protection as foundations of health equity [6]. Wherever Basic Income or guaranteed income is debated, decision-makers confront the same dilemma: whether evidence that is strong in association but contested in causation is sufficient to act.

Opinion remains divided on what these associations mean. Sceptics argue that the evidence consists overwhelmingly of associations, that the direction of causality is not established and that the health gains from additional income must diminish as income rises over time; Benzeval et al. note that there is less clarity about the particular role of income as a determinant of health, or about the mechanisms through which income interventions might affect it [7]. Microsimulation using alternative assumptions about labour market responses produces markedly different estimates of the mental health effects of Basic Income, and current models capture only material pathways, not psychosocial ones such as security or status [8]. Recent trials add further ambiguity. A large guaranteed income trial in the United States found short-term gains in stress reduction and food security but no significant improvement in physical or mental health [9], whereas a German randomised controlled trial (RCT) of a generous, unconditional and guaranteed payment found significant improvements in mental health, purpose in life and life satisfaction [10].

This combination of sometimes strong observational associations, contested causal inference and limited, heterogeneous trial evidence has left the debate in a position of equipoise that hampers policy decisions. Policymakers may reject causality outright, accept causality but doubt its strength, or reject income transfers for normative reasons regardless of evidence. Further systematic reviews are unlikely to resolve this, because the diversity of interventions and complexity of the evidence make conventional synthesis difficult [11]. We therefore asked a different question: given current evidence, how confident can decision-makers be in the health impacts of Basic Income, and what would further evidence be worth?

Structured Expert Elicitation (SEE) is a method of obtaining expert judgements, in quantitative or qualitative form, about uncertain quantities where data are limited or absent [12]. It is increasingly used to inform health care decision-making, and reference principles now guide its conduct [13,14]. To our knowledge, this is the first application of SEE conducted to reference-case principles to a population-level income policy, rather than a health technology. In this article, we report the four meetings of an interdisciplinary Expert Panel convened within a National Institute for Health and Care Research (NIHR) funded project on the credibility of evidence for welfare as a public health measure. We describe how panel members assessed the existing microsimulation evidence, the causal pathways from income to health, the methods used to estimate them and the implications for decision analysis. Because the panel’s deliberations constitute the analysis, our results also form the main body of our discussion.

The study makes original, rigorous and significant contributions. Its originality lies in applying SEE to a population-level income policy and in embedding elicitation in an iterative evidence-to-decision cycle, in which elicited judgements revise a microsimulation model, frame a value of information analysis and are set against the assessments of a lived experience panel and evidence on public preferences. Its rigour rests on adherence to reference-case principles, individual elicitation of judgements and declared biases before group discussion, iterative testing of panel recommendations in the model and public availability of every evidence pack, survey instrument and meeting summary, so that each stage can be audited and repeated. Its significance is both substantive and practical: it identifies the modelling choices that sustain disagreement about the health effects of income, shows that panel-recommended revisions leave the core estimates robust and reframes the question facing decision-makers in the UK and elsewhere from whether causality has been proven to whether the expected costs of acting on current evidence, or of waiting, justify the cost and delay of further research.

## Materials and methods

### Study design

The study formed part of NIHR project NIHR163264, ‘Examining credibility of current evidence for welfare as a public health measure: pathways, causation and cost-benefit of further research’. The project asks what value would be gained by improving confidence in evidence on cash-based welfare as a public health policy, in terms of fully eliminating uncertainty (the Expected Value of Perfect Information, EVPI), eliminating uncertainty around targeted relationships (the Expected Value of Partial Perfect Information, EVPPI) and the benefit of specific research designs (the Expected Value of Sample Information, EVSI). We work within a framework of Bayesian decision theory, in which uncertainty is treated as a continuum that further information can reduce at a cost [15]. Separate articles report the value of information (VoI) analysis presented to the panel [16], the assessments of the project’s Lived Experience Panel [17] and an examination of the health measures used in the model [18]. This article reports the Expert Panel’s elicited judgements.

We followed the reference principles for SEE set out by Bojke et al [13].: that elicitation should be transparent and reproducible; produce information fit for further analysis; adapt to practical constraints while maintaining consistent methods; elicit uncertainty in experts’ judgements; recognise and minimise common biases; use methods suitable for experts with lower levels of normative (statistical) skill; promote experts’ adaptive skills; capture and explain variation between experts; and motivate experts to express their beliefs. In line with the reference case, we prioritised experts with substantive knowledge of the quantities being elicited, quantities that experts might observe directly, and individual elicitation of beliefs rather than consensus alone [14]. The protocol is available on the Open Science Framework (OSF) [19].

No reporting guideline exists for structured expert elicitation in public health. We therefore report the study against the reference principles above, describe how the procedure evolved from the protocol and make all evidence packs, survey instruments and anonymised meeting summaries publicly available, so that each stage of the elicitation can be audited and repeated.

### The Expert Panel

The panel comprised the project’s principal investigator, co-investigators and consultants, including the public involvement lead and the Chair of the project’s Lived Experience Panel (Table 1). Members were selected to be interdisciplinary and to hold genuinely different views on the health impacts of welfare, so that proceedings would have the character of adversarial collaboration, in which disagreement is used to identify the evidence that might resolve it [20]. Members came from different career stages and backgrounds, but all had recognised expertise in measurement, causality or costing. Core membership was kept consistent across meetings so that debate could develop as evidence was reviewed. Members who could not attend a meeting completed the surveys and reviewed meeting materials. Because all panel members are authors of this article, we have treated potential allegiance bias as a central methodological concern, as described below.

**Table 1.** Expert Panel membership and expertise.

| Member | Expertise and role |
|---|---|
| Matthew Johnson | Public policy; principal investigator |
| Member | Expertise and role |
| Jason Madan | Health economics, decision modelling and Bayesian methods |
| Kate Pickett | Epidemiology; inequality and health |
| Daniel Nettle | Behavioural science; poverty, inequality and behaviour |
| Howard Reed | Economics and microsimulation |
| Peter McMeekin | Health economics and health services |
| Hareth Al-Janabi | Health economics |
| Aase Villadsen | Quantitative social science; longitudinal cohort data |
| Matthew Smith | History of health and medicine |
| Andrew Suggitt | Ecology and environmental science |
| Elliott Johnson | Public policy; public involvement lead |
| Julia Hines | Psychiatry and community leadership; Chair of the Lived Experience Panel |
| Sarah Stewart-Brown | Public health; wellbeing measurement |

### Procedure

Each meeting followed the same structured process. Two weeks before the meeting, members received an evidence pack containing background information, a summary of relevant evidence and modelling, and a set of questions in a survey adapted from the Structured Expert Elicitation Resources (STEER) Excel tool [21]. One week before the meeting, members returned their completed surveys. The day before the meeting, a summary of areas of agreement and disagreement was circulated to the panel. Each two-hour meeting, held online on Microsoft Teams, involved formal, structured discussion of: the nature, source and significance of uncertainty; processes by which uncertainty might be resolved through adversarial collaboration; and the programme of literature review and evidence development for the next meeting. Within a week, meetings were transcribed, corrected and summarised for members to revise and approve. Within two weeks, the approved summary was uploaded to OSF and the next stage of review and modelling began. Where evidence beyond the panel’s expertise was needed, we sought individual elicitation by email from other academics.

Surveys combined categorical judgements with free-text rationales. In the first survey, for example, members judged whether existing microsimulation estimates were likely to be a highly significant underestimate, significant underestimate, accurate, significant overestimate or highly significant overestimate; traced plausible causal pathways from income to mental and physical health; identified further evidence; and reported potential sources of bias in their own assessments, including disciplinary, ideological and lived experience influences. Guidance at each stage was intended to help members recognise and report such influences, in order to frame the evidence elicited, increase reproducibility and minimise bias. Table 2 summarises the content of each meeting reported here.

**Table 2.** Content of Expert Panel meetings reported in this article.

| Meeting | Evidence pack content | Elicitation |
|---|---|---|
| 1 04/06/2025 | Welfare health impact (WHI) logic model; existing microsimulation of three Basic Income schemes; review of evidence published since 2020 | Survey 1: accuracy of modelled estimates, causal pathways, further evidence and biases. Survey 2: further literature on selected pathways and on comparing experimental and observational evidence |
| 2 17/09/2025 | Strengths and weaknesses of the microsimulation model; review of evidence on income and diet, sleep and stress | Survey 3: use of non-UK evidence, comparisons of experimental and observational data, QALY valuation and costs of anxiety and depression; yes/no/maybe judgements on each methodological point |
| 3 19/03/2026 | Changing nature of evidence, 1975-2025; updated microsimulation; illustrative value of information (VoI) analysis | Structured discussion of the updated microsimulation and initial VoI analysis; issues raised and responses recorded |
| 4 12/11/2026 | Conjoint survey of public preferences; second Lived Experience Panel meeting; redeveloped Landman Tax-Transfer Model and updated health microsimulation; plan for rebuilding the Public Policy Preference Calculator (TriplePC) | Final survey: ratings of improvement across 33 elements in seven themes; overall improvement, confidence and direction of bias; free-text responses on change, unresolved areas, ways of addressing them and further evidence needed to decide |

The protocol planned six meetings examining, in turn, the WHI model and microsimulation; specific health conditions; inequality and behaviour; income security and stress; direct health impacts; and costs. The content of meetings evolved in response to the panel’s recommendations.

### Literature review

Rather than conducting a further systematic review, we used the panel’s discipline-specific expertise to identify the key sources informing members’ views, and supplemented these through snowballing, which is substantially more effective than protocol-driven searching for complex evidence [11]. For Meeting 1, we searched Google Scholar for evidence published since the scoping review by Gibson, Hearty and Craig [1], using terms covering poverty, income insecurity, income volatility, health, desperation, association and causal effects, and examined the bibliographies of identified reviews. We then added studies nominated by panel members in response to each survey. Subsequent evidence packs reviewed literature on pathways selected by the panel.

### Microsimulation and decision analysis

The microsimulation model combines a within-between panel model of the relationship between household income and health in UKHLS with the Landman Economics tax-transfer model, applied to Family Resources Survey (FRS) data [2,3,22]. The evidence packs presented the model’s estimates for three Basic Income schemes, developed in the team’s previous work [3] and updated for 2026/27 during the project [23], which were designed as pathways towards the Minimum Income Standard (MIS) [24], the income that members of the public agree households need for a minimum acceptable standard of living. Scheme 1, a starter scheme, pays working-age adults close to the Universal Credit standard allowance; Scheme 3 pays them the MIS budget for a single adult, excluding rent, Council Tax and childcare; and Scheme 2 sets payments halfway between the two. Health is measured using the SF-12 Mental Component Summary (MCS) and Physical Component Summary (PCS), with thresholds identified in other studies as indicating clinically significant depressive disorder (MCS-12 ≤ 45.6) and physical health problems (PCS-12 ≤ 50.0) [25,26], and the SF-6D used to estimate quality-adjusted life years (QALYs). We were unable to identify studies investigating a threshold for clinically significant mental health problems in general. We adopted the depression threshold because depression is more prevalent than, and frequently co-morbid with, other mental health problems, and refer to scores at or below it as indicating clinically significant anxiety and depression. Panel recommendations were used to specify revisions to the model. For decision analysis, we constructed an illustrative probabilistic sensitivity analysis, presented as a cost-effectiveness acceptability curve (CEAC) [27], and an EVPI analysis, for a hypothetical redistributive policy [28].

### Analysis and reporting

We summarised survey responses without individual attribution, reporting the distribution of categorical judgements and the range of rationales offered. We summarised meeting discussions from corrected transcripts. Because panel membership is public, anonymity cannot be guaranteed. In line with the protocol, we sought explicit consent to attribute views by name, both before data collection and in final publication drafts. To facilitate open discussion, we will delete recordings and transcripts following publication.

### Conflicts of interest and bias

All panel members are authors of this article; several authored the microsimulation being assessed; and several, through the Common Sense Policy Group, have advocated publicly for Basic Income. These are significant risks to the credibility of our conclusions. We sought to address them in four ways: by recruiting members with genuinely divergent views and disciplinary priors; by eliciting individual judgements before group discussion, to limit anchoring and conformity; by asking each member to declare their own potential biases; and by making the protocol, evidence packs and approved meeting summaries publicly available, so that others can scrutinise how evidence was weighed. A Lived Experience Panel, reported separately, provides a further check on the Expert Panel’s judgements.

### Ethics

Northumbria University’s Faculty of Health and Life Sciences Research Ethics Committee approved the study on 28 March 2025 (reference 9263). Panellists were recruited between 01/02/2024-01/12/2024. All panel members gave informed consent to participate, recorded electronically. All quotations are anonymised.

## Results

### Meeting 1: the logic model and existing microsimulation

Eleven of the 13 panel members responded to most questions in the first survey [29]. Judgements of the accuracy of the microsimulation estimates [3] were evenly spread (Table 3). Six respondents judged the estimates broadly accurate overall, four a significant underestimate and four a significant overestimate. Three respondents selected two adjacent categories, reflecting qualified rather than clear-cut judgements. No respondent judged the estimates a highly significant under- or overestimate.

**Table 3.** Panel judgements of the accuracy of existing microsimulation estimates of the health impacts of Basic Income, Survey 1.

| Judgement | Number of selections |
|---|---|
| Highly significant underestimate | 0 |
| Significant underestimate | 4 |
| Accurate | 6 |
| Significant overestimate | 4 |
| Highly significant overestimate | 0 |

Eleven respondents made 14 selections; three selected two adjacent categories.

#### Accuracy of the modelling

Members who judged the estimates an underestimate pointed to effects that the model omits altogether. These included the psychosocial benefits of income security, predictability and stability, independent of income level; the sense of belonging to a society that cares about one’s wellbeing; the interactive effects of improving health on co-morbid conditions; and the compounding benefits of secure income over the medium and long term, for recipients and for their families and communities. Some noted that health effects take time to materialise, so that estimates may understate both short-run remedial effects and, still further, the effects on childhood circumstances and the life course. Others argued that benefits to middle-income households may not be visible in data drawn from Britain’s comparatively unequal income distribution, and that the QALY valuation itself may be too low, given evidence that the public places greater weight on health gains for the most deprived than a utilitarian calculation implies.

Members who judged the estimates broadly accurate argued that the health benefits of income are likely to plateau rather than increase indefinitely; that true effects will vary considerably between individuals and areas; that the balance of over- and under-estimating factors is genuinely uncertain; and that the estimates are the most accurate assessment possible given currently available data.

Members who judged the estimates an overestimate raised two distinct concerns. First, higher-income individuals benefit from advantages correlated with, but not conferred by, income, including relative social position, so that the observed association between income and health may partly reflect these rather than the direct effect of higher income. A related concern was that a valuation of £30,000 per QALY may be too high relative to the £4,000-£13,000 per QALY that public health and NHS spending appears to achieve in practice [30,31]. Second, members raised methodological concerns: that using between-person coefficients to estimate the effect of a within-person change in income may substantially overstate the short-run effect, which some put at around a quarter of the between-person estimate; and that reverse causality and confounding may inflate the apparent relationship. A separate point, however, was that direct cost estimates covered anxiety and depression alone, because physical health costs proved too variable to quantify, so that the estimate of savings may in this respect be an underestimate.

#### Pathways to health

Members identified several plausible positive pathways from income to mental health: direct reductions in stress, anxiety and worry [32]; reduced fear of falling below a critical income threshold and reduced anxiety about volatility once income is secure [33,34]; improved diet following greater food security; reduced anxiety about other household members; greater social trust and cohesion; more social and physical activity; better sleep; and, for those able to move, access to green space and less crowded environments. Members linked low and volatile income directly to poor mental health, citing evidence on financial stress and depression [35]. They also identified risks: that increased income could increase alcohol consumption or access to poor-quality food, and that poor mental health may itself undermine financial stability.

Members traced positive pathways to physical health via improved diet; via disposable income and time for physical activity, identifying cardiovascular disease, cancer, diabetes, dementia and respiratory disease as most likely to be affected; via longer-term lifestyle choices once financial security removes the pressure to address only short-term needs; via better care for family members with health conditions; via better neighbourhood environments; and via improved mental health, which several members saw as a mediator of the income-physical health relationship. One member noted that disability rates have risen among working-age adults but not pensioners since 2010, a period in which pensioner incomes were comparatively protected. Members also identified risk pathways through weakened immune function, damp and mouldy housing, self-medication with alcohol, tobacco or drugs and poor sleep. Some cautioned that the direction of some relationships could run either way, and that for a small number of severe or congenital conditions causality may run predominantly from health to income.

#### Further evidence and bias

Members recommended evidence on the health effects of reduced inequality as distinct from poverty reduction; historical literature on the social determinants of mental health; long-run natural experiments such as the Manitoba Mincome experiment [36]; the Grossman model of health as capital requiring investment of time and money [37]; behavioural-economics evidence on scarcity and time orientation [38,39]; and environmental literature linking income to green space, air pollution and food affordability. In declaring potential biases, members cited disciplinary predispositions, including scepticism of universal, non-targeted approaches arising from training in economics; authorship of the modelling; membership of the study team; value commitments to social justice, redistribution and the social determinants of health; and lived experience of financial hardship. One member observed that freedom from bias is impossible in such an assessment, and that the more productive question is how evidence is weighed. To test these biases, members proposed longitudinal evidence tracing health trajectories after genuine income shocks, objective biomarker measures such as blood pressure and C-reactive protein, and long-term RCTs.

#### Outcome of meeting 1

The meeting reached consensus that it is difficult to disaggregate and parameterise each part of the logic model. Although evidence on individual relationships improves intuitive understanding of the model, it may not be possible to use it to improve the microsimulation, because of double counting of effects and a lack of robust analysis in the right context for each component. The panel concluded that confidence might instead be improved by drawing on studies in different contexts, providing greater detail and examples for each part of the model and presenting modelled impacts at geographical or group level.

### Meeting 2: methods, valuation and selected pathways

#### Use of evidence from other contexts

Responding to Evidence Pack 2 [40], the panel broadly supported using evidence from outside the UK, particularly on psychosocial impacts and poverty-related outcomes, provided that contextual factors such as welfare accessibility and inequality inform its interpretation. Most members favoured inclusive use of evidence, with general agreement that evidence from high-income countries is more directly applicable, but that excluding evidence from other contexts should be justified rather than assumed. Members highlighted a systematic review finding that experimental and quasi-experimental studies tend to show larger effects of income on children’s outcomes than fixed-effects approaches [41], which has implications for the generalisability of observational estimates.

#### Valuation of health

Members generally agreed that a range of QALY valuations should be used, with £20,000-£30,000 per QALY, consistent with National Institute for Health and Care Excellence (NICE) guidance, as a sensible base case [42]. Some suggested also using higher values reflecting wider government valuations of life years, and lower values of £4,000 or £13,000 per QALY based on estimates of the marginal productivity of health spending [30,31]. For the costs of anxiety and depression, members emphasised the need for recent UK-specific costing studies, noted that wider societal and long-term costs are often underestimated, and recommended a scoping review of recent costing studies beginning with Cardoso and McHayle [43].

#### Revision to the model

Members assessed each methodological feature of the model and recommended a series of revisions, which we implemented and report in Table 4. The main estimates proved robust. Extending the panel to 15 waves of UKHLS and using an unbalanced rather than balanced panel increased the sample from around 125,000 to around 591,000 observations, with results similar to those previously reported. Alternative thresholds for MCS-12 and PCS-12, set eight points below the UKHLS mean, made only minor differences to the estimated odds ratios. Alternative measures of mental health and wellbeing, including the General Health Questionnaire (GHQ-12) and Warwick-Edinburgh Mental Wellbeing Scale (WEMWBS), and self-reported health, showed associations with income in the expected direction. Measures of health service use were mixed: higher income was associated with more hospital outpatient visits, which may reflect greater capacity to attend appointments rather than worse health.

**Table 4.** Panel-recommended revisions to the income-health model and their effects.

| Issue raised | Revision | Effect |
|---|---|---|
| Sample size and attrition | Unbalanced panel; UKHLS Waves 1-15 | Around 591,000 observations rather than around 125,000; results similar |
| Validity of binary thresholds | Thresholds eight points below UKHLS mean (MCS-12 ≤ 43.2; PCS-12 ≤ 45.4) | Minor changes in odds ratios |
| Choice of health measure | GHQ-12, WEMWBS, self-reported health, disability and health service use | Wellbeing and self-reported health in expected direction; service use mixed |
| Household or individual income | Individual net income specifications | Smaller coefficients; some reversals requiring further analysis |
| Regional cost of living | Income interacted with region | No statistically significant interactions |
| Income volatility | Standard deviation of income across waves | Not statistically significant |
| Links to specific conditions | Distribution of MCS-12 and PCS-12 by diagnosed condition | Median PCS-12 over 12 points lower for cancer and over 18 points lower for coronary heart disease |
| Out-of-date schemes and prices | Schemes uprated to 2026/27 using 2023/24 FRS | Scheme 1 redesigned to be effectively fiscally neutral in static terms |

Source: Reed et al [23].

Uprating the three Basic Income schemes to the 2026/27 tax year, in 2026/27 prices, produced weekly payments for working-age adults of £96 (Scheme 1), £210 (Scheme 2) and £323 (Scheme 3, at the Minimum Income Standard [24]). Scheme 1 was subsequently redesigned around a progressive income tax schedule, with a £1,400 personal allowance and a rate rising from 21 per cent to 76 per cent above £200,000, so that it is effectively fiscally neutral in static terms. It raises average incomes in the poorest decile by £5,490 a year (42.4 per cent) and reduces those in the richest decile by £14,383 (11.2 per cent) [23]. The distribution of gains reinforces a point the panel raised repeatedly: because transfers, and therefore health gains, are concentrated at the bottom of the distribution, treating a QALY gained in the poorest decile as equivalent to one gained in the richest sits uneasily with the redistributive purpose of the policy.

#### The changing nature of evidence over 50 years

Members broadly agreed that understanding of how income and income inequality affect health is greater now than in the past, because of more robust evidence, data and methods. Several members observed that, in 1975, there was limited empirical evidence of a causal relationship between income and health inequalities, that public health focused on education and medical interventions rather than structural poverty and that historians tended to frame the link in terms of individual moral failing [44,45]. Members agreed that there is now broad consensus across disciplines that poverty harms health, with many accepting a causal link, while economists increasingly see the relationship as bi-directional. The IFS Deaton Review illustrates both points: people in poor health have lower educational attainment and incomes, are exposed to more crime and pollution and die younger, yet these relationships do not in themselves establish the direction of causation in the absence of experimental evidence [46], while regional inequalities in income, wealth, health and education reinforce one another [47]. Health economists typically view income as a driver of demand for health care, following the Grossman model of the demand for health [37], while recognising other pathways.

Members traced a shift in attention from absolute to relative income, especially after the Black Report [48], while noting, consistent with the Easterlin paradox [49], that the income-health gradient is steepest at the bottom of the income distribution. Advances in microeconometrics, panel data and computing now allow income-health relationships to be explored with far greater sophistication than in 1975. Mental health, stigmatised and under-recognised in 1975, is now widely understood to be shaped by income inequality, and large inequalities in mental health have emerged at younger ages in recent birth cohorts [50]. One member noted that the 1970s also saw growing recognition of the influence of household and family structure on health, amid shifting gender roles, and greater acceptance of income transfers in supporting wellbeing. Yet members also warned that public health may still overemphasise individual behaviour and agency at the expense of structural explanations. One member criticised parts of sociology and psychology for drifting towards symbolic and emotional frameworks at the cost of material realities, and argued that political and elite interests shape which evidence is promoted. Another observed that public health discourse increasingly frames good health as a route to wealth rather than the reverse. Landmark reports have nonetheless shaped policy and belief, even where implementation has lagged [51], and the Deaton Review concludes that how the inequalities that concern policymakers are framed matters greatly for policy [52].

### Meeting 3: decision analysis and the plausibility of modelled effects

Alongside the revised model described above, Evidence Pack 3 presented an illustrative value of information analysis of a hypothetical redistributive policy, together with comparisons between the modelled health effects of income and the gains achieved by interventions evaluated in controlled trials [53]. That analysis, and its implications for decisions about further research, are reported separately [16]. Here we report only the panel’s judgements of it.

At the third meeting, on 19 March 2026, members noted that the re-estimated income-health model found associations in the expected direction across all the health measures examined and that revised thresholds for clinically significant problems made little difference to the results. Four members discussed whether summary scores could be mapped directly to EQ-5D-based QALYs, avoiding reliance on a separately licensed measure, although one cautioned that the EQ-5D underestimates mental health.

Members also asked for inequality measures set against familiar comparators, for greater attention to where health gains fall through distributional cost-effectiveness analysis and for clearer definitions of technical terms for non-specialist audiences. One noted that the estimates do not separate income gained through increased hours of work from a ‘pure’ Basic Income effect.

Members endorsed the aim of the VoI approach, to weigh the cost of remaining uncertainty against the cost of gathering further evidence rather than requiring conclusive evidence before acting, but identified two limitations: the analysis captured only statistical uncertainty from the income-health regressions, not structural uncertainty about causal mechanisms, and it modelled only the health benefits of the policy, not its costs. Two members identified reverse causality as the core unresolved uncertainty, and one suggested testing longer lags using the growing time depth of UKHLS or the British Household Panel Survey. Another cautioned against focusing solely on health, because redistribution at whole-society scale may bring community-level benefits that individual-level estimates miss. Members also proposed distinguishing a health system (payer) perspective from a societal one and using the Atkinson index [54] to incorporate preferences for equality.

These recommendations shaped the final analyses. QALYs are now estimated directly from the SF-6Dv2 utility index available in UKHLS; cost savings are estimated from both an NHS and personal social services perspective and a broader one including patients’ costs; QALYs are valued at both NICE (£35,000) and Green Book (£70,000) values; and policy costs are represented in the VoI analysis by the deadweight loss of redistribution [16,23]. Mapping to the EQ-5D, longer lags, labour supply responses, equity weighting and formal incorporation of structural uncertainty remain outstanding.

### Meeting 4: final assessment of the evidence

Evidence Pack 4 presented the first wave of a conjoint survey of public preferences, an analysis of the second meeting of the Lived Experience Panel [17], the redeveloped Landman Tax-Transfer Model with updated health estimates [23] and a plan for rebuilding TriplePC [55]. Before the meeting, members completed a final survey rating how far the evidence had improved across 33 elements identified during the project, grouped into seven themes, with free-text responses on how the evidence had changed, what remained unresolved and what further evidence would be needed to inform a decision to implement. Ten of the 13 members completed the survey and an eleventh the overall assessment only.

Four of the 11 respondents judged that the microsimulation evidence had improved to a large extent over the project, six to a moderate extent and one to a small extent. Confidence that a Basic Income at the level of the starter scheme would improve population health was higher for mental health (median 85 out of 100) than for physical health (median 75). Four respondents judged that the modelling slightly overestimates the health effects of Basic Income, four that it is about right and three that it underestimates them; none thought it more likely to be an overestimate than at the start of the project.

Across the 33 elements, the median rating was a moderate improvement (Table 5). Improvement was rated highest for ‘data and sample’ and ‘health economics and value’, in which between a fifth and a quarter of responses indicated a large or very large improvement, and lowest for ‘income and its dynamics’, ‘behaviour, funding and the wider economy’ and ‘integration, public preferences and communication’, in which more than four in ten indicated no or only a small improvement. The range of health outcome measures, the VoI analysis and the redeveloped tax-transfer model were rated most improved. Many low ratings reflected elements beyond the scope of the modelling, such as the population-level effects of greater equality, or analyses that had not been reported clearly. Members described the evidence as having become more precise, robust and transparent rather than simply more favourable to Basic Income. In one member’s words, the findings ‘have become more precise, more nuanced and more explicit about what remains unknown’; another described the modelling as ‘battle-hardened’ through being opened to scrutiny. One regarded the VoI analysis as the most important addition, because it reframes the research question from whether the evidence is conclusive to what further research is worth. For most members, the project reinforced rather than changed their views.

**Table 5.** Final ratings of improvement in the evidence by theme (n = 10)

| Theme | Median | Large or very large (%) | None or small (%) |
|---|---|---|---|
| Data and sample | 3.0 | 25 | 15 |
| Health economics and value | 3.0 | 22 | 20 |
| Measuring health | 3.0 | 16 | 28 |
| Causal inference and uncertainty | 3.0 | 10 | 38 |
| Integration, public preferences and communication | 2.0 | 18 | 45 |
| Income and its dynamics | 2.0 | 4 | 50 |
| Behaviour, funding and the wider economy | 2.0 | 6 | 44 |

Note: medians of ratings from 1 (not at all) to 5 (to a very large extent); percentages are shares of all responses across the elements in each theme, including those not rated. Ratings record improvement relative to each respondent’s own view of the evidence, so themes they already judged well evidenced had less room to improve. Source: Evidence Pack 4 [55].

Causality remained the main unresolved issue. Members noted that observational data and statistical controls cannot fully eliminate reverse causality, unobserved confounding or selection, that the simulation uses the between-person coefficient most exposed to feedback from health to income and that longer lags remain untested, so that the modelling is ‘directionally right but its magnitude is uncertain’. Other outstanding elements include the static treatment of labour supply, the illustrative treatment of policy costs and structural uncertainty in the VoI analysis, the equal weighting of QALYs, the restriction of the simulations to adults and the integration of lived experience and public preferences into the model. In reflections prepared for the project’s final conference, one member added that models also miss the harm done by the conditional welfare system itself, through stigma, sanctions and uncertainty, which an unconditional payment would remove, and the ‘double dividend’ of security that allows people to invest in their long-term health.

Asked what further evidence would be required to inform a decision to implement, two members considered that none was needed, while six favoured a pilot or trial, for scientific reasons and to build public and political confidence. Another sought a clearer explanation of the schemes’ assumptions, such as revenue neutrality, and evidence to test claims raised in public engagement, such as whether Basic Income reduces incentives to work. Members proposed linked administrative and health records, natural experiments such as the extension of West German pensions to people in the East after reunification and reruns of the modelling using within-person changes and longer lags. Others proposed a geographically controlled pilot with an extensive process evaluation. One member stressed that delay is not free, because each year of delay forgoes the modelled health gains: on current estimates, around 29,000 QALYs a year from the starter scheme alone, worth £1.01 billion at the NICE value.

## Discussion

Across four meetings, an interdisciplinary panel with genuinely divergent priors assessed the credibility of current evidence that Basic Income would improve health. Four conclusions emerge.

### Broad acceptance of causality, contested magnitude

First, the panel broadly accepted that income has a causal effect on health, but disagreed about its magnitude. This mirrors the shift that members described between 1975 and 2025, from limited evidence and moral explanations of poverty to broad cross-disciplinary acceptance of a causal link. The even spread of judgements about the accuracy of the microsimulation, with no member choosing either extreme, suggests that disagreement concerns degree rather than direction. That disagreement has identifiable sources. Arguments for underestimation concern omitted mechanisms, especially income security and predictability, which observational models based on the amount of income cannot capture [3,8]. Health effects also take time to materialise, so that a model restricted to adults and untested over longer lags is likely to understate effects that accumulate over the life course, especially those of poverty in childhood on health in adulthood. Arguments for overestimation concern identification: confounding by correlates of income, reverse causality and the use of between-person estimates to predict within-person change. These are different kinds of uncertainty, requiring different evidence to resolve. The final assessment showed the same pattern: four members judged the modelling a slight overestimate, four about right and three an underestimate.

### Parameterising the logic model has limits

Second, the panel concluded that the pathways in the logic model cannot be parameterised separately without double counting. This has important implications for VoI analysis. EVPPI, which identifies the parameters driving decision uncertainty, requires a decision-analytic model of the causal pathway from intervention to outcomes. The panel’s judgement suggests that such a model should be built at a level of aggregation that the data can support, with mechanisms used to inform priors on overall effects rather than estimated individually. Further conceptual work, for example through directed acyclic graphs or system dynamics, may help to establish what a trial should measure, even if it cannot support a full EVPPI analysis.

### Robust estimates, contested interpretation

Third, panel-guided revisions left the main income-health estimates robust to sample, threshold and measure. What remained contested was not the stability of the estimates but their interpretation. Members concerned about overestimation pointed to confounding and to advantages correlated with, but not conferred by, income; members concerned about underestimation pointed to the omission of pathways through the security and predictability of income. These concerns pull in opposite directions, and the panel did not reach consensus on which dominates. The contribution of elicitation is to quantify their relative weight rather than resolve it by assumption. The final assessment confirmed that members regard the direction of the effect as established but its magnitude as uncertain; formal incorporation of these judgements into the VoI analysis remains to be completed.

### From whether to act to how to act

Fourth, by the end of the project the panel’s disagreement concerned how to act rather than whether the evidence was strong enough to consider acting. Most members judged the evidence strong enough for serious policy consideration: two judged that a decision could be made now, while six favoured a pilot or trial, partly as a means of building public and political confidence. As one member put it, trials may be ‘communication devices as much as sources of epistemic gain’. Members also emphasised that delay carries costs: if the modelled effects are broadly right, each year of delay forgoes health gains of around 29,000 QALYs from the starter scheme alone, a cost that VoI analysis counts explicitly [16].

One member offered a longer historical perspective. In reflections prepared for the project’s final conference, they recalled that a guaranteed income was recommended in the United States in the late 1960s as a foundation for preventing mental illness but was not adopted, for political rather than evidential reasons, and that major reforms such as the replacement of psychiatric asylums with community mental health care were implemented without rigorous piloting [44]. The lesson they drew was that good ideas may need timing and bold decisions as much as further testing.

### What evidence would resolve the disagreement?

Members proposed longitudinal evidence on health trajectories after genuine income shocks, objective biomarker outcomes and long-term RCTs. The panel also endorsed cautious use of evidence from other contexts, noting that experimental studies tend to find larger income effects than fixed-effects analyses [41]. Recent trials illustrate both the promise and the difficulty of such evidence: an unconditional payment of €1,200 a month for three years in Germany improved mental health [10], whereas a large US trial of a guaranteed income of $1,000 a month, also for three years, did not [9]. Differences in design, generosity, duration and context make such results hard to transfer. Whether such a trial would justify its cost and delay is a question for value of information analysis, which we address separately [16].

The further evidence that members proposed maps onto the two sources of disagreement identified above. Within-person analyses, linked administrative and health records and natural experiments, such as changes in pension and food assistance eligibility, address the identification concerns of members who judged the modelling an overestimate, because they isolate changes in income and could reduce reliance on self-reported outcomes and clarify the timing of changes in income, employment and health. Longer lags and long-term trials of secure, unconditional payments address the concerns of those who judged it an underestimate, by testing whether effects accumulate over time and arise from the security as well as the amount of income. No single study is likely to resolve both.

### Implications beyond the UK

Although the evidence assessed here is from the UK, the dilemma it addresses is global. In many low- and middle-income countries, cash transfers are already established and the question is less whether to provide them than how generous, unconditional and secure they should be; elsewhere, Basic Income and guaranteed income pilots have produced health findings that are difficult to transfer [4,9,10]. The approach reported here is transferable to such settings. It requires a panel combining disciplinary and lived expertise, a model linking income to health outcomes and a structured process for eliciting and documenting judgements, but not the large trials that are often unaffordable or politically infeasible. It can also accommodate local evidence on mechanisms, such as the security of income and the conditionality of support, that panel members and residents identified as central. Applying the approach in a lower-income setting, where poverty is deeper and the health gains from additional income are likely to be larger, would test the generalisability of our findings and is a priority for future research.

### Strengths and limitations

The study’s main strength is the structured, transparent elicitation of individual judgements from an interdisciplinary panel with divergent views, following established reference principles [13]. Its rigour rests on individual elicitation before discussion, explicit declaration of biases, iterative testing of panel recommendations in the model and public availability of all materials. Its main limitation is allegiance: all panel members are authors, several developed the model under assessment and several advocate for Basic Income. We have sought to mitigate this through individual elicitation before discussion, explicit declaration of biases, publication of materials and the parallel Lived Experience Panel, but readers should weigh our conclusions accordingly. The panel is small and drawn largely from UK institutions. The meeting structure evolved from the protocol in response to panel recommendations, which strengthened its relevance but reduced its pre-specification. Finally, the decision analysis reported here is illustrative, and considers only sampling uncertainty. Our account of the final meeting draws on members’ written assessments rather than on the discussion itself, and the final survey was completed in full by ten of the 13 members. The evidence and the panel are also drawn from a high-income setting, and the transferability of the findings to low- and middle-income countries remains to be tested.

## Conclusion

Structured expert elicitation offers a way through the equipoise that characterises debate on Basic Income as a public health measure. Our panel broadly accepted a causal contribution of income to health but disagreed on its magnitude, for reasons that trace to identifiable modelling choices. By making those reasons explicit, and by translating them into quantified uncertainty, elicitation allows decision-makers to judge whether current evidence is sufficient to act, or whether the value of further research justifies its cost and delay.

Over the course of the project, members judged that the evidence had become more precise, robust and transparent rather than simply more favourable to Basic Income, while its magnitude remained contested. Most judged it strong enough for serious policy consideration, and the remaining disagreement concerned whether to act now or through a pilot or trial. For decision-makers, the question is therefore less whether causality has been proven than whether the expected costs of acting on current evidence, or of waiting, justify the cost and delay of further research [16]. The approach is transferable to other settings, including low- and middle-income countries, in which decisions about income policy must be made before definitive evidence is available.

The study is, to our knowledge, the first to bring structured expert elicitation, conducted to reference-case principles, to a population-level income policy and to link it to microsimulation, decision analysis and lived experience. Its rigour rests on individual elicitation before discussion, declared biases, iterative testing of panel recommendations and full public availability of materials. Its significance lies in giving decision-makers a transparent basis for deciding whether to act, trial or wait on upstream policies whose health effects cannot readily be established by trials, a question that now faces governments across income settings.

## Data Availability

The protocol, survey instruments, evidence packs and anonymised summaries of each panel meeting are available on the Open Science Framework (https://osf.io/ug2af/files/6m5rw). Individual survey responses cannot be shared publicly because panel members, who are named in the article, could be identified from them. Requests for access to the survey data can be made to the Northumbria University Research Ethics and Integrity team, quoting project reference 9263.

## Acknowledgments

In preparing this manuscript, the authors used Claude, a large language model developed by Anthropic (Claude Opus models, accessed through https://claude.ai), between November and December 2026 to suggest edits to the language, structure and length of the text; to update values quoted in the text from the authors’ model outputs; to improve accessibility of tables, and to format the manuscript for submission. We checked all suggested text, sources and values against the original analyses and sources, and take full responsibility for the content of the manuscript.

